# Enrolling and Retaining Families Underrepresented in Research for a Randomized Trial of Infant Genomic Screening: The BabySeq Project Experience

**DOI:** 10.64898/2026.12.04.26369690

**Authors:** Bethany Zettler, Michelle A. Ramos, Shernine Lee, Sonya Farrell, Roxann C. Harvey, Gabriela Bess, Sarita Edwards, Crystal T. Stephens, Sheyenne Walmsley, Casie A. Genetti, Rose E. Heald, Elizabeth Silberholz, Jonathan Hatoun, Madison R. Hickingbotham, Sofia C. Medina-Pardo, Priyal Agrawal, José Manuel González De Aledo-Castillo, Stephanie A. Coury, Makayla Cutter, Sandra Hodges, Ramin Homayouni, Shannon Terek, Iris Ortiz-Rivera, LéShon Peart, Stephanie Bivona, Mustafa Tekin, Rachel Leftwich, Regan Veith, Bryn D. Webb, Robert D. Steiner, Sophia M. Adelson, Christina G. Tise, Makena Caron, Nidhi Shah, Stuart Lipsitz, Stacey Pereira, Hadley Stevens Smith, Kurt D. Christensen, Hakon Hakonarson, Nathaniel H. Robin, Bruce R. Korf, Bruce D. Gelb, Carol R. Horowitz, Nina B. Gold, Robert C. Green, Ingrid A. Holm, The BabySeq Project Team

## Abstract

**Purpose:** Genomic sequencing (GS) in the first year of life can inform preventive care, but relevant data from populations underrepresented in genomic research are limited. We describe community-informed enrollment and retention in the second iteration of the BabySeq Project, a randomized controlled trial (RCT) of GS conducted in pediatric primary care clinics, which aims to assess the feasibility and impact of GS in infants from underrepresented populations.

**Methods:** Parents of infants under one year old were recruited from pediatric clinics serving predominantly underrepresented communities in five U.S. cities, guided by a Community Advisory Board.

**Results:** Of 2,321 families (infant + one parent) approached, 663 (28.6%) enrolled. Most enrolled infants (93.2%) were from one or more populations underrepresented in genomic research based on parent-reported race and ethnicity (n=523, 89.6%), household income (n=313, 53.6%), and/or parent education level (n=64, 11.0%). Multiracial infants were enrolled at the highest rate (59.1%; adjusted OR 2.69, p<0.001 compared with overall enrollment rate). Among 539 parents who provided a reason for declining, 38.6% cited general disinterest in research and 7.6% cited concerns specific to genetic testing. Retention did not differ by race, ethnicity, language, household income, parent education level, or insurance. Retention increased with each additional recruitment contact (OR 1.41, 95% CI 1.20 - 1.66).

**Conclusion:** Community-engaged recruitment in pediatric primary care settings led to successful enrollment of a diverse cohort for an RCT of infant GS. Retention was highest after multiple recruitment touchpoints, and parents who declined participation cited general hesitancy about research more frequently than concerns specific to GS.

## Introduction

Genomic sequencing (GS) can detect disease predispositions in infants before clinical symptoms develop.^1,2^ For a growing number of these conditions, early diagnosis can lead to treatment that may alter the course of disease.^3,4^ However, genomic research, including research on screening, has included predominantly participants who identify as non-Hispanic White and have above average socioeconomic status.^5^ Therefore, relatively little is known about how families from different communities would respond to infant GS if it were offered more widely. We use the term “underrepresented in genomic research” to refer to (a) families with infants from racial and ethnic groups shown to be underrepresented in biomedical research (individuals who identify other than White and non-Hispanic), and (b) families with lower socioeconomic status (household income below 200% of the federal poverty level and/or education less than high school or equivalent), consistent with categories used by the All of Us Research Program.^6^ Engaging underrepresented communities in GS research is essential to promoting its equitable implementation, which is of particular importance as disease-modulating treatments for genetic conditions become more widely available.^3^

The newborn and early childhood period is a feasible time to integrate GS into screening to enable preventive medicine. This precedent exists through public health newborn screening (NBS), which has been offered to virtually every infant born in the United States, and to infants in many other countries, for more than 60 years.^7,8^ Most programs exploring GS of newborns have built on existing NBS programs, including GUARDIAN, Early Check, and BRIDGES-NBS in the United States, and the Generation Study in England.^9–13^ Add-on strategies may identify additional health conditions shortly after birth within the established NBS workflow, but have been met with some challenges to incorporating GS technology into public health programs.^14^

The BabySeq Project, alternatively, examined GS of infants offered outside of the standard NBS workflow. The first iteration of BabySeq (2015–2019) randomized newborns to sequencing or standard care, approaching parents in the well-baby nurseries and neonatal intensive care units of Boston hospitals.^5,15^ Participation included obtaining informed consent and saliva samples from two biological or rearing parents per family, and collecting a venous blood sample from the newborn.^15^ Newborns in the sequencing arm underwent exome sequencing with return of results for conditions presenting in childhood, and parents in both arms completed surveys. This study produced early evidence on the medical and psychosocial outcomes of newborn sequencing, however, the families who enrolled were predominantly non-Hispanic White and of above average education level and socioeconomic status.^16–26^

As described within, the second iteration of the BabySeq Project (Clinicaltrials.gov identifier NCT05161169) moved recruitment into pediatric primary care, expanded the infant enrollment eligibility timeframe up to one year of age, and offered enrollment to one biological parent or legal guardian of infants at well-child visits.^27^ We chose this setting for three reasons. First, primary care is where GS outside of NBS could plausibly be offered in practice. Infants are seen regularly with parents available for consent and discussion of results, sample collection is a routine clinical procedure, and the child’s own clinician could manage genomic findings in the context of other preventive care. Second, enrollment in the primary care setting allows parents to consider the option of GS during multiple routine pediatric visits. Third, community-based participatory research in adult and pediatric genomic implementation studies has demonstrated the feasibility of primary care and pediatric recruitment, using parent- and patient-centered approaches developed with clinicians, patients and advocates.^28–31^ While this setting may be plausible, little is known about how families respond to infant GS offered as an optional screening tool within pediatric care. Guided by a Community Advisory Board (CAB) and interviews with parents in the states where enrollment was planned,^32^ recruitment occurred at clinics serving predominantly communities underrepresented in genomic research in five U.S. cities. Here we describe recruitment and retention processes, potential participants’ reasons for decline, and strategies that proved successful to promote inclusion of underrepresented communities in infant GS research.

## Methods

### Study Sites

Families (defined as one infant and one parent or legal guardian) were recruited at pediatric primary care clinics affiliated with five academic medical centers. Study locations reported here include Birmingham, AL (University of Alabama at Birmingham), Boston, MA (Boston Children’s Hospital), Detroit, MI (Corewell Health), New York City, NY (Mount Sinai), and Philadelphia, PA (Children’s Hospital of Philadelphia). Each site selected one or more pediatric clinics to partner with for enrollment based on patient volume and demographics of families served, focusing on those underrepresented in genomic research (Supplemental Table 1).

### Community Engagement

The study team identified community members from recruitment sites in Birmingham, Boston, and New York City to serve on the BabySeq CAB. A flyer and letter were created to advertise this opportunity. Local study teams distributed information to previous research participants and members of other CABs, and presented at relevant meetings such as parent groups. The study team met with each interested individual for an introductory conversation, with the goal of convening a group representing multiple backgrounds in terms of age, location, and life experience. The 10 CAB members included local parents, community-focused healthcare workers (midwife, patient navigator), previous genomic research participants, and rare disease advocates. The goals of the CAB were to help make key protocol decisions and minimize barriers to participation; to inform outreach, recruitment, and retention strategies for populations underrepresented in genomic research; and to partner on research questions and analyses. Study team representatives met regularly with the CAB by videoconferencing to help design the protocol, consent, and recruitment methods and continued this partnership throughout the entire study, including addressing challenges that arose. CAB members received an annual stipend for their participation. Protocol changes made in response to CAB input are summarized in Table 1. Community input was also collected prior to study initiation through interviews with Black/African American and Hispanic/Latino parents whose children received care at the participating clinics, focused on how infant GS research could be designed to encourage participation among underrepresented communities.^32^

**Table 1:** Protocol Input from Community Advisory Board. Revisions to the original protocol suggested by the CAB and implemented via protocol amendments, including rationale for each decision.

| **Revisions with CAB Input** | **Rationale** |
|---|---|
| Requiring consent of only one parent or legal guardian for infant participation. | Promotes inclusion and reflects the range of real-world family structures. |
| Revising the informed consent form language to 8th grade reading level. | Promotes comprehension of study details, risks, and benefits. |
| Offering the option to consent remotely with an electronic signature on a smartphone. | Promotes accessibility and reduces burden of traveling for in-person study visits. |
| Offering texting as a contact option for study communications. | Promotes communication and accessibility. |
| Creating educational materials appropriate for participants with low health literacy. | Provides accessible information on genetics concepts. |
| Adjusting “blinded” study design to remove requirement that a sample be collected from infants in the control group. | Avoids discomfort for infants that would not receive testing and reduces skepticism over how samples are used. |
| Removing requirement that a sample be collected from parents at baseline for cascade testing of monogenic disease risks (MDR). | Increases parent autonomy by providing the option to consent for cascade testing after an MDR is identified. Reduces skepticism over how samples are used. |
| Adding optional cascade testing for first and second degree relatives at no cost through the study. | Reduces potential financial barriers for relatives to have testing after an MDR is identified. |
| Offering a heel stick sample collection in clinic rather than a venous blood draw. | Reduces pain and distress over invasive sample collection, promotes accessibility by not requiring a separate phlebotomy appointment. |
| Adjusting from an increasing compensation schedule (\$25 for baseline survey, \$50 for post-disclosure survey, and \$75 for the final 6-month survey) to \$50 for each study timepoint. | Reflects the time needed for initial enrollment and provides consistency in study payments. |

### Pediatricians

Local BabySeq team members at each site introduced the study at clinic staff meetings before recruitment began. The BabySeq team established partnerships with pediatricians designated as “clinic champions” at each recruitment clinic. Clinic champions were identified through relationships with site physician-investigators or volunteered based on their interest in genomics implementation. The clinic champions met regularly with study staff to provide insight into local processes and to tailor research procedures within the clinic. All pediatricians in each clinic were invited to participate in a brief genomics education intervention designed by collaborators at the HudsonAlpha Institute for Biotechnology.^33^ Pediatricians were also invited to join quarterly project update meetings, and had the opportunity to earn Maintenance of Certification (MOC) Part 4 quality improvement credit through the American Board of Pediatrics for their participation.^34^

### Recruitment and Consent

Recruitment was initiated in January 2023. One parent or legal guardian (hereafter “parent”) provided consent for infant participation. Enrollment was offered to English- and Spanish-speaking parents, aged 18 years or older, of infants under one year of age who received well-child care at each participating practice. Infants who had previously undergone genome or exome sequencing were not eligible, and parents of twins or other multiples were asked to enroll only one infant given the randomized trial design. Sequencing results were included in the child’s medical record and shared with the pediatrician.^27^ Clinical research coordinators (CRCs) who either originated from or had experience working with the target communities were hired to enhance culturally responsive recruitment and participant engagement efforts. In Boston and New York City where clinics served a large Spanish-speaking population, bilingual CRCs who spoke Spanish and English fluently were hired. All written study materials were available in Spanish as well as English. Prior to launching recruitment, study genetic counselors (GCs) provided CRCs with training in the informed consent process using mock sessions and a consent conversation guide that covered the study design, potential results, possible risks and existing protections including the Genetic Information Nondiscrimination Act, and data sharing.

CRCs reviewed clinic schedules weekly to screen potential participants. Eligible infants were entered into a REDCap screening database to track contacts and family response, with the goal of approaching all eligible families at least once before the infant’s first birthday.

Approaches included mailing letters and flyers, meeting parents in person at well-baby visits, and conducting recruitment phone calls. When approaching parents in person, the team coordinated with the pediatrician to avoid disrupting clinical care. Based on CAB input, the research team requested that pediatricians provide a “warm hand-off” whenever possible, by introducing parents to the research team who then explained more about the study. Since enrollment was available throughout the first year of life, parents could learn about the study at multiple visits and had time to consider participation. Many recruitment and participant education materials were available on-demand through the study website (www.babyseqproject.org) and were developed with input from the CAB (Supplemental Figure 1).

Parents who expressed interest met with a CRC in person or remotely for an enrollment session in which the CRC described the study, answered questions, and obtained written informed consent if the parent chose to enroll.^27^ GCs were available for further discussion with parents if requested, and the length of each consent session was recorded.

After completing a baseline survey, participants were randomized 1:1 to the control arm or GS arm, with randomization stratified by site and parent-reported infant race and ethnicity.

Parents provided family history information, and infants in the GS arm had a blood sample collected, typically by heel stick or as an add-on to a clinical heel stick or venous blood draw. Approximately four months after enrollment, a GC met with parents in both arms for results return which was typically virtual. Families in both arms received a family history report, and families in the GS arm also received sequencing results after analysis and reporting as previously published.^27^ Parents completed a survey after results disclosure and a final survey six months later.^27^ Participants were compensated with a $50 gift card after each survey for a total of $150 for completion of the entire study.

### Retention

Retention strategies were based on successful methods developed by previous studies and on input from the CAB.^29,30^ CRCs were paired with families through the entire study and comprehensive contact information was collected at enrollment, including phone, email, mailing address, a backup point of contact, any notes to build rapport with the family, and preferred method and day/time to contact. Texting was available as a communication method with parent consent, and CRCs tracked clinic schedules to meet families in-person as needed throughout the study. An electronic birthday card was sent by the study on the child’s first birthday.

Messaging through the electronic medical record (EMR) portal was also used to contact enrolled parents to schedule disclosure visits, and pediatricians were occasionally asked to help contact parents who were especially hard to reach for disclosure. A final letter was mailed to parents who could not be contacted for disclosure. Study materials were available in print in clinic and electronically on the study website, and all included the study logo and consistent branding.

Survey invitations were sent automatically through REDCap. If a survey was not completed within one week, the CRC called the parent to remind them and then immediately sent the survey link manually by email and/or text. Five manual contact attempts were made for each incomplete survey. Parents were able to actively withdraw and stop contact at any point. Gift card incentives were sent within one business day of survey completion, and were typically electronic and available for immediate use. Physical gift cards were offered when preferred by parents.

### Data Collection

Demographic data were collected from the EMR as part of the screening process, and self-reported data were collected by survey for participants who enrolled. For enrollment analyses, EMR data were used since survey responses were not available for non-enrolled families. For descriptions of the randomized cohort and to analyze retention, parent-reported data were used. CRCs entered data into a REDCap database, including contact information provided by the parents and sociodemographic data abstracted from the EMR (sex assigned at birth, preferred language, type of health insurance, and race and ethnicity). Child race and ethnicity was recorded as a single variable with multiple selections allowed (American Indian, Native American, Alaska Native; Asian; Black or African American; Native Hawaiian/Pacific Islander; White or European American; Middle Eastern or North African/Mediterranean; Hispanic/Latino(a); Unknown/none of these fully describe me; Prefer not to answer). When more than one category was selected, the response was coded as “Multiracial/Multiethnic.” Parent-reported data on the child’s race and ethnicity were collected on the baseline survey (“What category or categories best describe your child? Check all that apply”), along with parent education level, household income, household size, and receipt of nutrition benefits.

The number of contact attempts by letter, email, phone call, or in-person was tracked for each family, along with the outcome of each approach (“enrolled,” “declined,” or “undecided”, with “undecided” defined as not providing a final “yes” or “no” response). For parents that declined, CRCs asked the open-ended question, “Can you tell me the main reason you don’t want to participate?” CRCs recorded the exact wording whenever possible and then categorized each response into one or more thematic categories, which were expanded over time as new reasons were reported.

### Data analysis

Recruitment data were summarized using descriptive statistics, including the average number of contacts per family and the outcome of each family approached (enrolled, or not enrolled through active or passive decline). The likelihood of enrollment was analyzed across recruitment site, infant sex, infant race and ethnicity, family language, and infant insurance status. For each analysis, unknown values were excluded and groups with fewer than five individuals were combined into a single “Other” category. Because enrollment rates differed by site, bivariate and multivariable analyses were stratified by recruitment site using complex survey methods.^35^ Enrollment rates across sites were compared using Pearson’s chi-square, and enrollment rates across levels of each demographic variable were compared using the Rao-Scott chi-square, which accounts for stratification by site. A multivariable logistic model for enrollment was then developed, using the Akaike information criterion (AIC) to select covariates from among the four a priori demographic characteristics. For variables that remained significantly associated with enrollment, we used deviation coding rather than the more usual reference coding, in order to compare the odds of enrollment for each group with the overall rate. We report these adjusted odds ratios with 95% confidence intervals. A Holm correction was used to adjust for multiple comparisons.

Retention was defined as completion of the final six-month survey among the 584 randomized families. This was compared across parent-reported demographic characteristics, including parent education and household income, and analyzed by the number of recruitment contacts before consent. All statistical analyses were conducted using R software (version 4.4.1).

## Results

### Enrollment

Between January 2023 and February 2025, a total of 2,347 families were approached to enroll in BabySeq (870 at Boston Children’s Hospital, 548 at Mount Sinai, 490 at University of Alabama at Birmingham, 416 at Corewell Health and 23 at Children’s Hospital of Philadelphia). Twenty-six infants were found to be ineligible, most commonly because they had previously received clinical exome or genome sequencing. Of 2,321 eligible families approached, 663 (28.6%) enrolled. The remaining 1,658 (71.4%) included families who actively declined (n = 671; 28.9%) and families who remained undecided (n = 987; 42.5%).

The average number of contacts from the first approach to enrollment was 2.1 (standard deviation [SD] 1.5, range 1–10, median 2). Approximately half of those who eventually consented (49.9%) did so at the first approach, and 84.3% consented by the third contact (Supplemental Figure 2). The median infant age at consent was 88 days, or 2.9 months (mean 122 days, SD 98 days, range 3–364 days). Approximately half of infants (52.0%) enrolled by 3 months of age, and 77.5% by 6 months of age. The average consent session lasted 17.6 minutes (SD 8.7, range 10–65).

Enrollment rates differed significantly by recruitment site (Supplemental Table 2). After stratifying by site, enrollment rates differed significantly by infant race and ethnicity and by family language (34.2% for Spanish-speaking and 28.1% for English-speaking families). They did not differ by infant sex or by insurance status. In the multivariable model, only race and ethnicity remained significantly associated with enrollment. Among infants with known race and ethnicity, 32.9% enrolled. Enrollment was higher for families of infants recorded as Multiracial/Multiethnic (59.1%; adjusted odds ratio [aOR] 2.69 relative to the overall rate, 95% CI 1.77-3.82, p < 0.001) and Hispanic/Latino(a) only (43.1%; aOR 1.40, 95% CI 1.09-1.80, p = 0.03). Of infants recorded as Multiracial/Multiethnic, 71.3% were Hispanic/Latino(a) in combination with another race or ethnicity. Enrollment was lower for families of infants recorded as Black/African American (29.2%; aOR 0.76, 95% CI 0.61-0.94, p = 0.03) or White (24.8%; aOR 0.61, 95% CI 0.44-0.83, p = 0.007).

### Characteristics of the Randomized Cohort

After providing informed consent, 584 parents (88.1%) completed the baseline survey, which was required for full enrollment and randomization. The remaining 79 parents either actively withdrew consent (n = 11, 1.7%) or passively discontinued (n = 68, 10.3%) by not responding to five requests to complete the baseline survey. The most commonly reported reasons for active withdrawal were loss of interest (n = 6) and lack of time (n = 4). Rates of randomization did not differ significantly by any demographic measures.

Among the 584 randomized infants, parent-reported race and ethnicity was 39.0% Black/African American, 25.3% Hispanic/Latino(a), 18.7% Multiracial/Multiethnic, 6.3% White, 4.8% Asian, 1.2% American Indian or Alaska Native, 0.5% Middle Eastern or North African, and 4.1% unknown (Table 2). Spanish was the preferred language for 12.0% of families. Over half of families (53.6%) reported an annual household income under 200% of the 2024 federal poverty level, including 31.2% below 100% of the federal poverty level. Income data were not available for 21.1% of families who did not report income and/or household size. 39.4% of parents reported their education level as high school or less (28.3% high school graduate and 11.0% less than high school). Most infants (67.6%) had public insurance, and 65.4% of families received supplemental nutrition benefits. In total, 544 participants (93.2%) were considered underrepresented in genomic research based on race and ethnicity (n=523, 89.6%), household income (n=313, 53.6%), and/or parent education level (n=64, 11.0%).

**Table 2:** Randomized cohort demographics. Demographic characteristics of infants who were randomized, collected from parent survey responses. Parents reported household income and household size, which was used to calculate relationship to 2024 federal poverty level.

| **Characteristic** | **Number (%)**<br>N = 584 |
|---|---|
| **Median age at consent** - months | 2.9 |
| **Sex** - # of infants (%) |  |
| Female | 272 (46.6%) |
| Male | 312 (53.4%) |
| **Language** - # of infants (%) |  |
| English | 514 (88.0%) |
| Spanish | 70 (12.0%) |
| **Racial or ethnic group** - # of infants (%) |  |
| American Indian or Alaska Native | 7 (1.2%) |
| Asian | 28 (4.8%) |
| Black or African American | 228 (39.0%) |
| Hispanic or Latino | 148 (25.3%) |
| Middle Eastern or North African | 3 (0.5%) |
| Multiracial and/or Multiethnic | 109 (18.7%) |
| White | 37 (6.3%) |
| Unknown or unreported | 24 (4.1%) |
| **Parent education level** - # of families (%) |  |
| Less than high school graduate | 64 (11.0%) |
| High school graduate | 165 (28.3%) |
| Some post-high school training | 89 (15.2%) |
| Associate (2-year) degree or certificate | 80 (13.7%) |
| Bachelor's degree | 98 (16.8%) |
| Graduate or professional degree | 68 (11.6%) |
| Unreported | 20 (3.4%) |
| **Household income** - # of families (%) |  |
| Below 100% of 2024 Federal Poverty Level (FPL) | 182 (31.2%) |
| Above 100% and below 200% of 2024 FPL | 131 (22.4%) |
| Above 200% of 2024 FPL | 148 (25.3%) |
| Unreported income or household size | 123 (21.1%) |
| **Supplemental nutrition benefits** - # of families (%) |  |
| No | 164 (28.1%) |
| Yes | 382 (65.4%) |
| Unreported | 38 (6.5%) |
| **Insurance status** - # of infants (%) |  |
| Government plan | 395 (67.6%) |
| Military health care | 7 (1.2%) |
| No insurance | 17 (2.9%) |
| Other type of insurance | 8 (1.4%) |
| Private health insurance | 106 (18.2%) |
| Unreported | 51 (8.7%) |

### Reasons for Decline

In total, 539 parents who actively declined participation provided a reason for their decision (80.3% of 671 parents who actively declined participation; 32.5% of total 1,658 families who did not enroll). One hundred parents gave more than one reason and 132 parents did not provide a reason (Supplemental Table 3).The most common reason was general disinterest in research participation (208 of 539 parents, 38.6%), followed by disinterest in this project specifically (137 of 539 parents, 25.4%), limited time (95, 17.6%), and not wanting the child to have an extra heel stick for sample collection (60, 11.1%). Forty-one parents (7.6%) specifically indicated that they did not want their child to have genetic testing. Concerns about data sharing (n = 13) or insurance discrimination (n = 4) were uncommon. When declining parents were asked about ways to improve the study, 72 suggestions were provided (Table 3). Many of these reflected their reasons for declining, such as shortening the study or avoiding a heel stick. Seven parents indicated that they would be interested if their child was older than the 12-month age limit.

**Table 3:** Suggestions for improvement from declining families. Responses from parents who declined participation when asked, “Is there anything we could improve that might make you more likely to participate?”

| **Suggestion for improvement (Thematic buckets)** | **Representative quote(s)** | **Number reporting** |
|---|---|---|
| If the study took less of my time | "Too busy with 2 kids". Mom said the study sounds interesting but does not feel like she has enough time to join. | 34 |
| If my child didn't have to have a sample collected | "Saliva collection would be better option"<br>"Changing sample collection to not involve heel stick." | 24 |
| If the study was offered later when kids are older | Mom said she would consider joining if her child was older than one year. She said she was "paranoid about taking blood from the baby".<br>“Right now I'm busy and working two jobs it’s too much.” She said we can improve by asking another time when the kids are older. | 7 |
| If there were better laws to protect privacy or if my child's data wasn't shared | Mom would not want this data available to someone that she doesn't know where anyone could use it. Would be interested if she could retrieve/delete it.<br>“If it was just screening I would be interested, but I don't want my baby's genetic information to be shared more largely.“ | 6 |
| If could decide which conditions I wanted to learn about | Mom felt anxious about learning something that could not be treated. She felt that the study could improve if the testing included only treatable conditions. | 1 |

### Retention

After randomization, 509 parents (87.2%) provided family history information and, in the GS arm, a sample from the infant for sequencing. Two parents in the control arm withdrew because of loss of interest, and 11 in the GS arm withdrew because they did not want their child to have a sample collected. Results were disclosed approximately four months after enrollment, and 481 parents (94.5% of those who reached this stage) attended a disclosure session. Of these, 444 (92.3%) completed the post-disclosure survey and 420 (87.3%) completed the final survey six months later. Three control-arm parents withdrew at the disclosure stage due to a loss of interest, and one withdrew before the final survey, citing concerns about providing data online. Overall, 420 of 584 randomized parents (71.9%) completed the final survey: 218/292 (74.7%) in the control arm and 202/292 (69.2%) in the GS arm (p = 0.17) (Figure 1).

**Figure 1.**
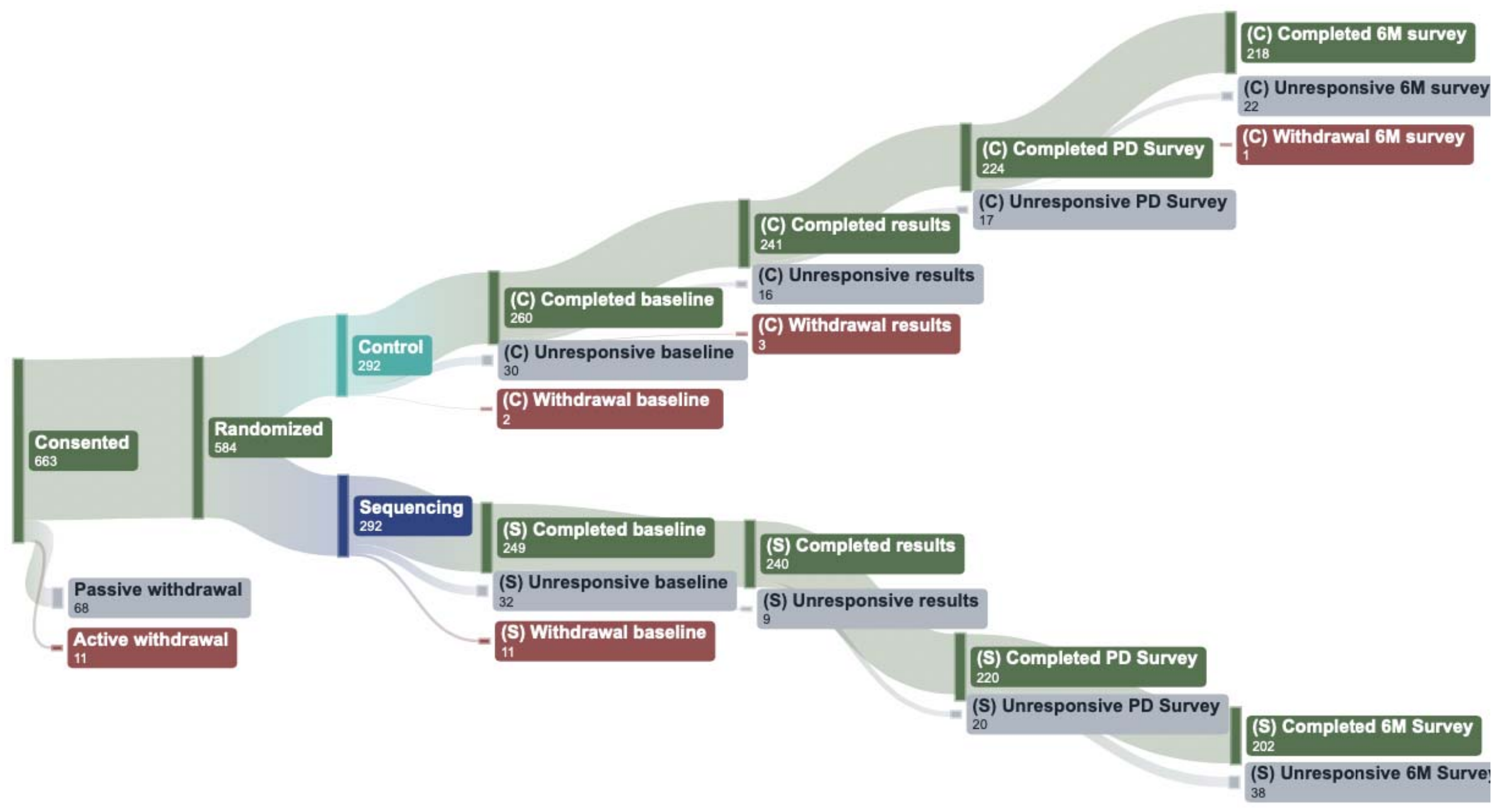
Study Flow. Outcomes of 663 infants whose parents initially provided consent to participate. Green indicates a step was completed, grey indicates unresponsiveness, red indicates active withdrawal from the study. (C) indicates control arm, (S) indicates sequencing arm, PD indicates post-disclosure survey, 6M indicates six month post-disclosure survey

Retention at the final survey did not differ significantly by recruitment site, infant sex, parent-reported race and ethnicity, language, parent education, household income, or insurance. After controlling for these variables, the only significant predictor of retention was the number of recruitment contacts before consent. Each additional contact was associated with greater odds of completing the final survey (OR 1.42, 95% CI 1.20–1.68, p < 0.001). All 22 parents who consented after six or more contacts completed the final survey, compared with 65% of parents who consented at the first approach (Figure 2).

**Figure 2:**
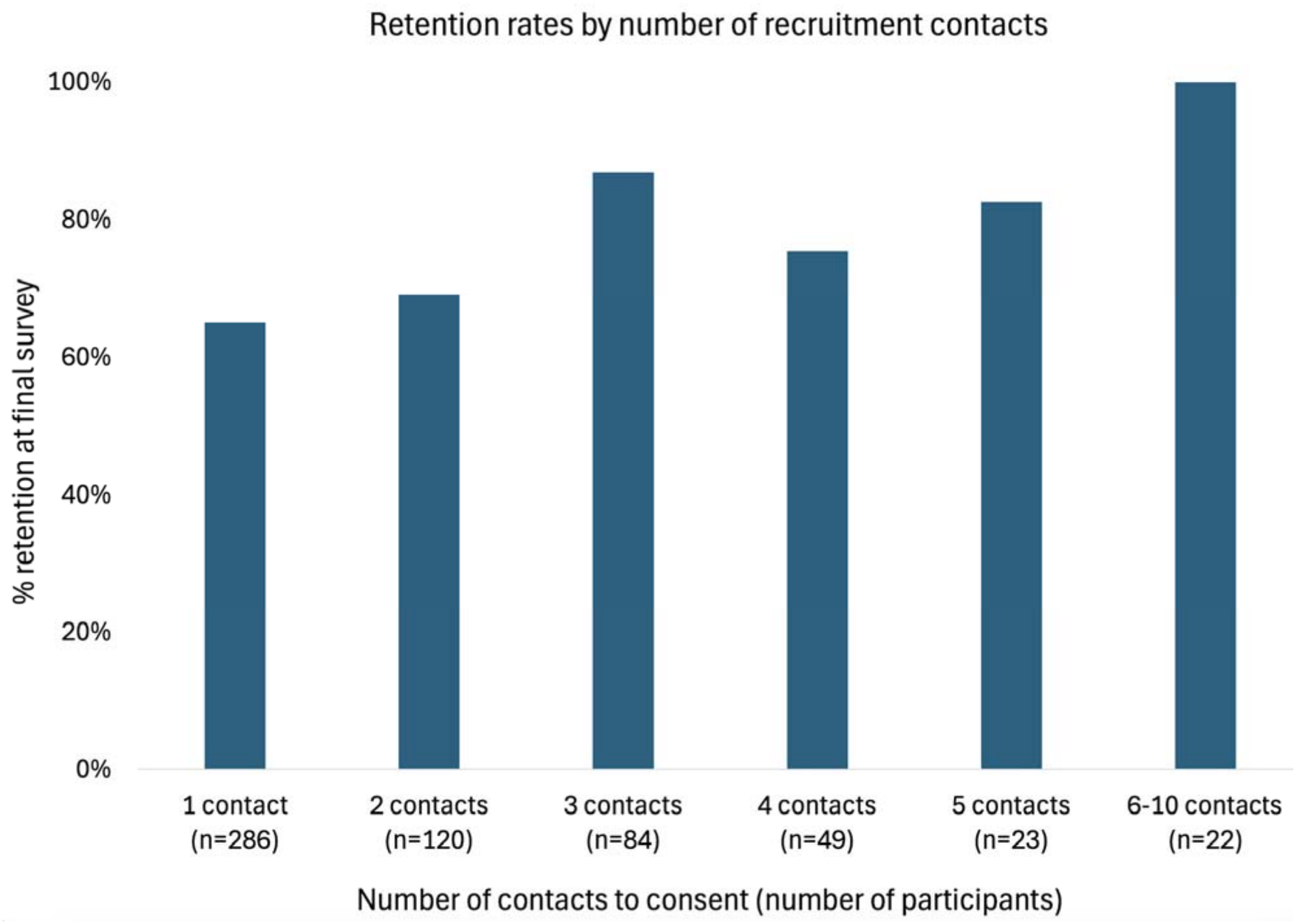
Retention by number of contacts. X axis indicates the number of contacts between a parent and CRC during the study recruitment process (initial approach to informed consent). Y axis indicates the percentage of parents who engaged in that number of contacts and went on to complete all steps of the study through the six-month post-disclosure survey. Additional recruitment contact was significantly associated with greater odds of completing the final survey.

## Discussion

This second iteration of the BabySeq Project enrolled a cohort in which 93.2% of randomized infants were from backgrounds historically underrepresented in genomic research. The diversity of this cohort largely reflects the clinic populations where recruitment occurred, which were intentionally chosen because they served many families from backgrounds underrepresented in genomic research. Compared to the first BabySeq study where the enrollment rate was 6.9%, our enrollment rate of 28.6% may reflect effects of significant community engagement, CAB input, provider partnerships, an increase in clinical genetic testing and public awareness,^36^ and multiple recruitment timepoints throughout the first year of life compared to enrolling in the short post-partum window in the first BabySeq study. Once our diverse cohort was enrolled, retention rates were similar across all sociodemographic metrics and we did not identify any differences in active nor passive withdrawals.

We found that consent was often not just a one-time interaction, but for the majority of families involved two or more contacts throughout the first six months of life. This pattern of recruitment is only possible when screening is offered over time, for example through longitudinal relationships in pediatric primary care. Other research has emphasized the importance of relationship-building and trust between clinical research staff and participants for successful recruitment in pediatric research.^37^ It is possible that populations with historic distrust of the medical system may especially benefit from relationship-building with a consistent representative of the research team,^38,39^ and importance of relationship-building was repeatedly emphasized by the BabySeq CAB.

Programs that build on the NBS blood spot often approach parents during the first days after birth, when many new parents have described feeling overwhelmed.^5,10^ Our data suggest that parents may feel more comfortable hearing about the study multiple times and considering participation over time before providing informed consent. For programs enrolling through standard NBS, one potential strategy could be to recruit during pregnancy to extend the timeline for education and enrollment. Consistent with this approach, in our study parents who engaged with more contacts prior to enrollment were also more likely to complete the entire project.

Rates of enrollment differed by race and ethnicity, and were higher among Multiracial families (most of whom had Hispanic ethnicity) and Hispanic families, lower among Black, and lowest among White families. Part of our success in enrolling Multiracial and Hispanic families may be our use of recruiters who were from the communities from which we were enrolling. Recruitment efforts in other fields have found that concordant race and ethnicity between research staff and participants is associated with significantly higher consent rates, including among underrepresented racial and ethnic groups.^39^

Among parents who provided a reason for decline, general disinterest in research was five times higher than objections specific to genetic testing. Concerns about data sharing or insurance discrimination were also rare. GUARDIAN reported a similar pattern, with lack of interest cited by 30.9% of decliners who provided a reason, and concerns about genetic research or privacy by fewer than 4%.^10^ These data suggest that building trust in research and science overall should remain a central priority to address barriers to recruitment in genomic screening research. In the first iteration of BabySeq, parents who declined after a detailed consent session reported privacy and insurance concerns far more often than parents who declined prior to the informational session (40.6% vs. 6.3%).^5^ Thus, the reasons parents provide, and the choices they make, may depend on the amount and type of information they receive prior to making a decision.

Programs that add GS to traditional NBS have reported higher consent rates, including 72.0% in GUARDIAN, in part because there are fewer requirements for participation.^10^ While we prioritized accessibility to the extent possible, our trial involved randomization, a separate sample, a disclosure visit, and three surveys, and our enrollment rate likely reflects those additional burdens. Retention rates were high, and families remained in the study at similar rates regardless of race and ethnicity, language, income, education, or insurance. Although attrition is a well-recognized challenge in longitudinal research, we successfully obtained six-month survey data from 87% of families who had results disclosed.^40^ We had originally planned for an increasing compensation strategy to promote long-term retention, but received feedback from our CAB that a consistent payment was more reliable and a better reflection of the time required to enroll in the study.

This study has several limitations. Reasons for decline were recorded and categorized by CRCs and were only available for about one third of parents who did not enroll, and parents who never engaged with a CRC may hold different views. We are specifically missing the views of the majority of parents who remained undecided about participation after receiving information about the study. Race and ethnicity for non-enrolled infants were collected exclusively from medical records, which may not reflect how parents would describe their child. Race and ethnicity for enrolled infants was reported by parents rather than analyzing genetic ancestry. Enrollment rates varied considerably across sites. Diverse research participant enrollment also required substantial infrastructure, including a CAB, locally hired bilingual CRCs, clinic champions, a pediatric education program, and in-person recruitment over two years. Finally, the sample size is small and the study enrolled only English- and Spanish-speaking families in five U.S. cities, limiting generalizability. Ongoing work has implemented recruitment at five extension sites: Lebanon, NH (Dartmouth Health); Madison, WI (University of Wisconsin); Miami, FL (University of Miami); Minneapolis, MN (Children’s Minnesota); and Palo Alto, CA (Stanford University). Outcomes of this full cohort will be reported when follow-up is complete.

Several lessons from our experience may be useful to others designing pediatric genomic research. Partnering with a CAB and incorporating their suggestions into protocol amendments made the study more accessible for families underrepresented in genomic research, including requiring consent from only one parent and collecting samples only from infants randomized to sequencing. CRCs hired from local communities served by each clinic were able to approach families repeatedly during routine care and build relationships with families. Partnerships with pediatricians allowed warm hand-offs that introduced families to the study through a clinician they already trusted, and MOC credit was an effective incentive for pediatrician involvement. Offering enrollment across the first year of life gave parents time to learn more and make an informed decision, and those who took more time were the most likely to remain engaged.

## Data Availability

De-identified, aggregate enrollment datasets and code as described in this manuscript are available upon reasonable request to the corresponding author. De-identified sequence data resulting from the BabySeq2 Project will be deposited to an appropriate repository according to the NIH Genomic Data Sharing Policy.

## Acknowledgments

Special thanks to the BabySeq Project Community Advisory Board for their ongoing guidance.

## Author Contributions

Conceptualization: C.R.H., N.B.G, R.C.G., I.A.H.; Data curation: B.Z., S.F., R.E.H., M.R.H., S.C.M., P.A., J.G.C., S.A.C., M.C., S.H., I.O.R.; Formal analysis: B.Z., S.L., K.D.C.; Funding acquisition: R.H., N.S., S.P., H.S.S., K.D.C., H.H., B.R.K., B.D.G., C.R.H., N.B.G., R.C.G., I.A.H.; Investigation: S.P., H.S.S., K.D.C., N.B.G., R.C.G., I.A.H.; Methodology: C.A.G., S.L., S.P., H.S.S., K.D.C., C.R.H., I.A.H.; Project administration: B.Z., M.A.R., S.L., S.W., E.S., J.H., S.H., S.T.; Resources: R.C.H., G.B., S.E., C.T.S., S.W., C.R.H.; Supervision: B.Z., M.A.R., S.L., C.A.G., R.H., S.T.; Visualization: B.Z., S.L.; Writing-original draft: B.Z., M.A.R., C.A.G., C.R.H., R.C.G.; I.A.H.; Writing-review & editing: S.L., S.F., R.C.H., G.B., S.E., C.T.S., S.W., R.E.H., E.S., J.H., M.R.H., S.C.M., P.A., J.G.C., S.A.C., M.C., S.H., R.H., S.T., I.O.R., L.P., S.B., M.T., R.L., R.V., B.D.W., R.D.S., S.M.A., C.G.T., M.C., N.S., S.L., S.P., H.S.S., K.D.C., H.H., N.H.R., B.R.K., B.D.G., N.B.G.

## The BabySeq Project Team

Alexandra Aldarondo, Christine Batchelder, Alan H. Beggs, Delante Bess, Clement Bottino, Alyssa Carter, Meagan Cochran, Tanner F Coleman, Joy Dean, Maya C. del Rosario, Erin H. Drake, Kelly East, Veronica Fettig, Richetta Givens, Dana Goodloe, Lynae Jane Hanks, Margaret Harr, Whitley V. Kelley, Graham Krasan, Christina Kratlian, Elizabeth Kring, Camila Tan Lam, Neil Lamb, Matthew S. Lebo, Ariel Levchenko, Anna Lewis, Renia Lorjuste, Erica Lopez, Lisa M. Mahanta, Priyal Marathe, Amy L. McGuire, Anna Nagy, Jada Pugh, Jill Oliver Robinson, Harini Somanchi, Alanna Strong, Darani Ashley Thammavongsa, Alexandria Hope Thomas, Morgan Bryars Turner, Marcelo Vargas, Terry Wall, Angela G. Williams, Trinisha Williams, Julie Zenger-Hain, Hana Zouk

## Ethics Declaration

The Boston Children’s Hospital Institutional Review Board (IRB) approved the BabySeq2 Project as the single IRB for this multi-site study (Protocol # IRB-P00041626) and all other site IRBs ceded review. Enrolled participants provided written informed consent. De-identified data about families who declined participation were also included in this analysis, with IRB approval to collect limited demographic information and reasons for decline as part of the larger protocol.

## Generative AI Use

During the preparation of this work the authors used Claude Sonnet 5.5 in order to replicate analyses and improve readability. After using this tool, the authors reviewed and edited the content as needed and take full responsibility for the content of the publication.

