## Supplemental materials for "Enrolling and Retaining Families Underrepresented in Research for a Randomized Trial of Infant Genomic Screening: The BabySeq Project Experience"

Supplemental Table 1: Recruitment Clinic Demographics	2

Supplemental Figure 1: Recruitment and Education Materials	3

Supplemental Figure 2: Cumulative Enrollment by Number of Contacts	5

Supplemental table 2: Enrollment rates by sociodemographic factors	6

Supplemental Table 3: Reasons for decline	7

### Supplemental Table 1: Recruitment Clinic Demographics

Legend: Data for overall patient populations of clinics selected for recruitment.

| **Site** | **Patient population / demographics** |
| --- | --- |
| Boston Children’s Hospital Primary Care Center (CHPCC) - *Boston, MA* | 16,000 pediatric patients   - 45% Black / African American - 35% Hispanic / Latino - 15% non-English speaking - Most living in low-income neighborhoods |
| Children’s of Alabama Primary Care Clinic - *Birmingham, AL* | 4,200 pediatric patients   - 80% Black / African American - 8% Hispanic / Latino |
| Mount Sinai Pediatric Associates Practice - *New York City, NY* | 10,000 pediatric patients   - 34% Black / African American - 40% Hispanic / Latino |
| Karabots Pediatric Primary Care Center of Children's Hospital of Philadelphia - *Philadelphia, PA* | 32,000 pediatric patients   - Majority low-income households - 78% with government health insurance |
| Corewell Health Royal Oak and Farmington Hills Pediatric Clinics - *Detroit area, MI* | 17,000 births per year   - 45% Black / African American - 6% Hispanic / Latino |

### Supplemental Figure 1: Recruitment and Education Materials

Legend: Examples of patient-facing recruitment and education materials suggested by the Community Advisory Board and revised with their input.

Newborn screening fact sheet
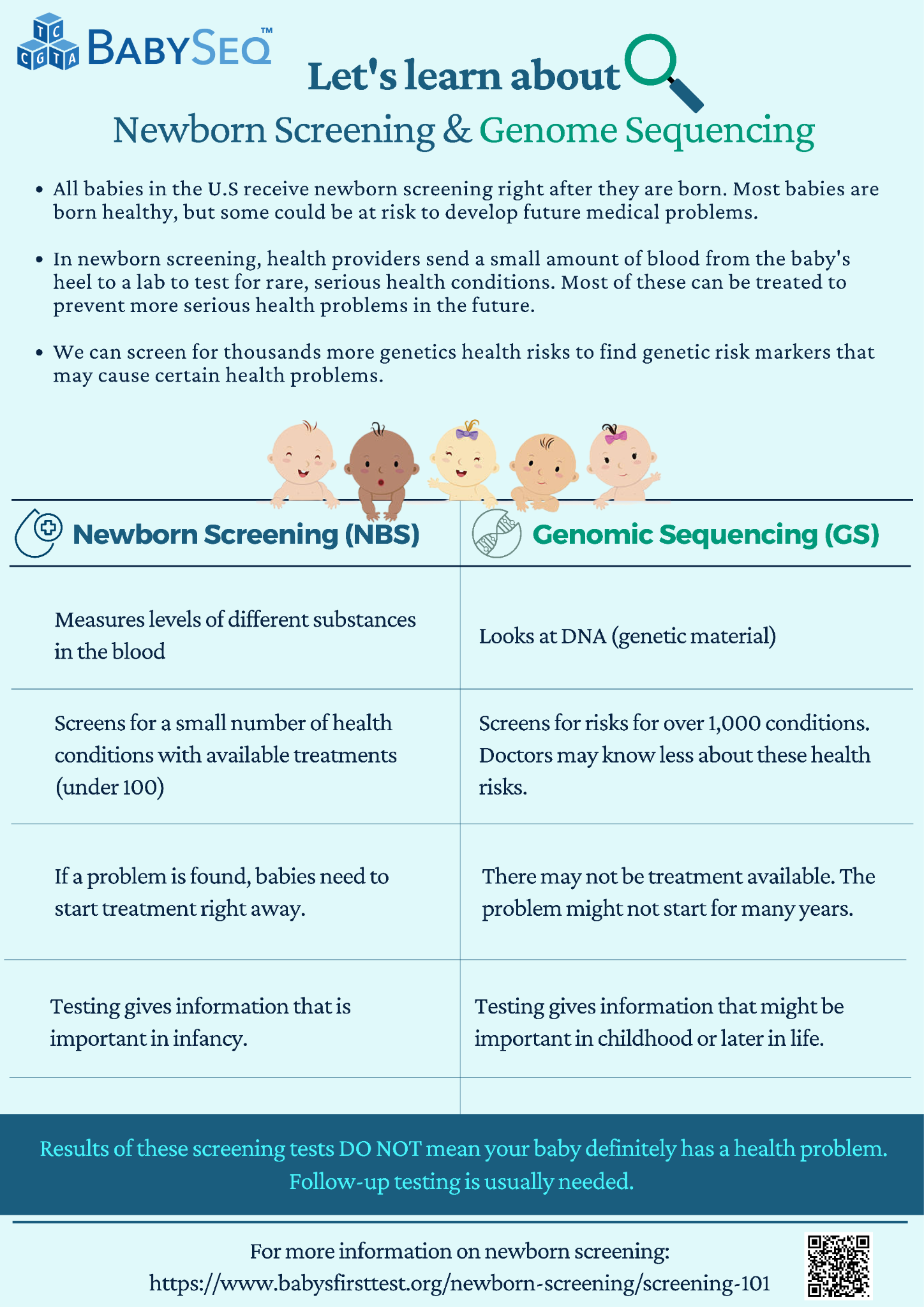

Types of results

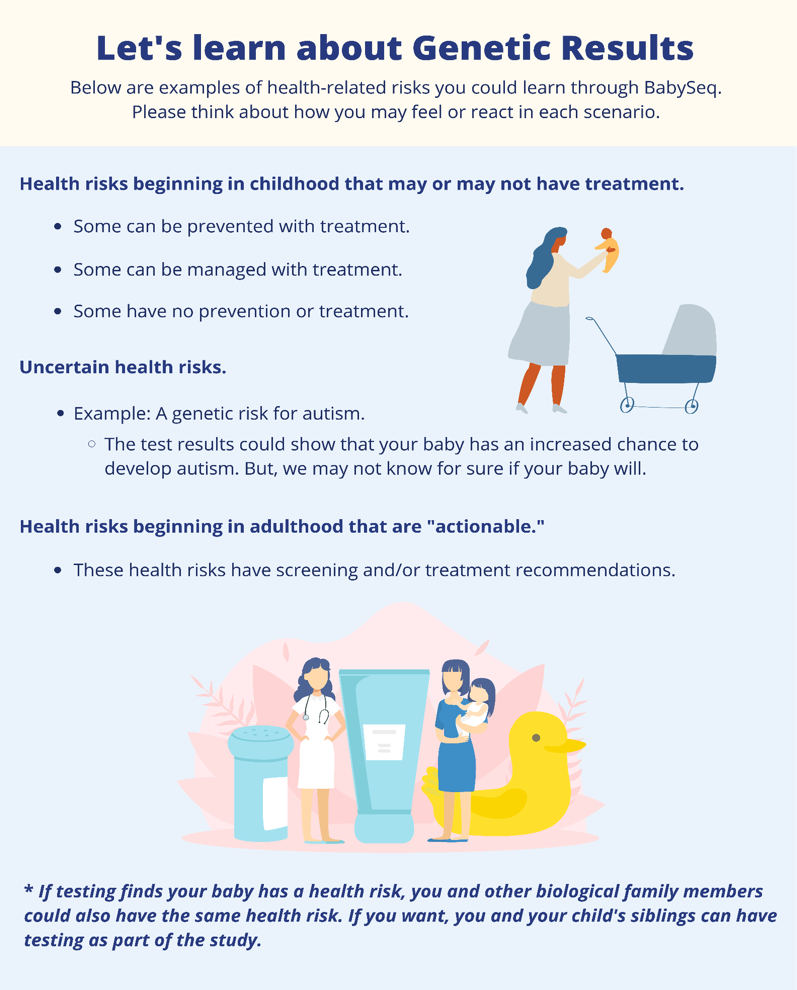

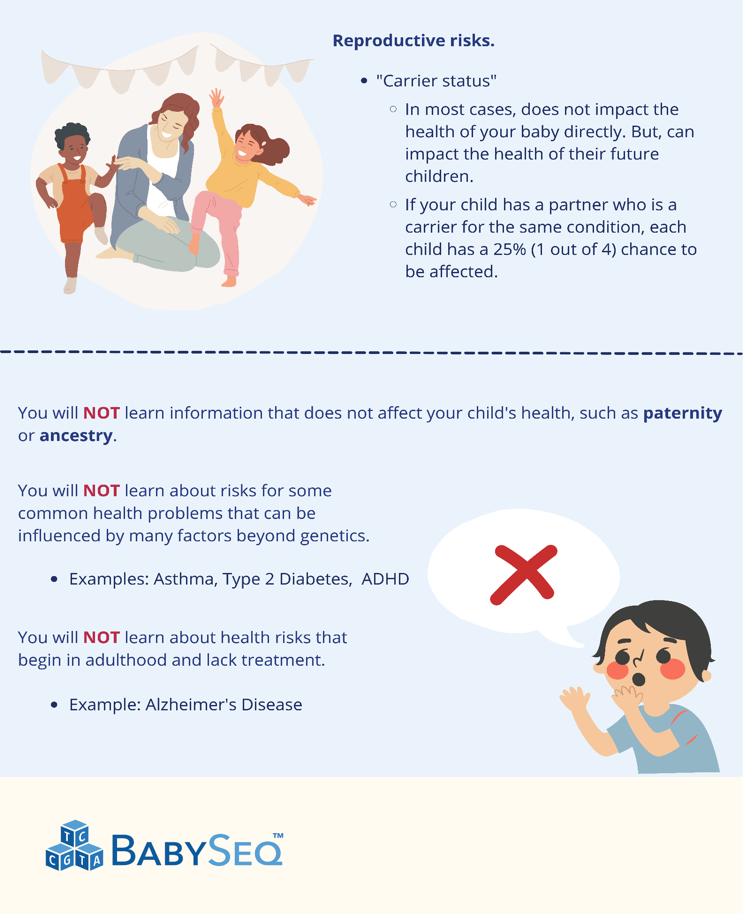

### Supplemental Figure 2: Cumulative Enrollment by Number of Contacts

Legend: X axis indicates the number of contacts between a parent and CRC during the study recruitment process (initial approach to informed consent). Y axis indicates the cumulative number of parents consented after each recruitment contact.

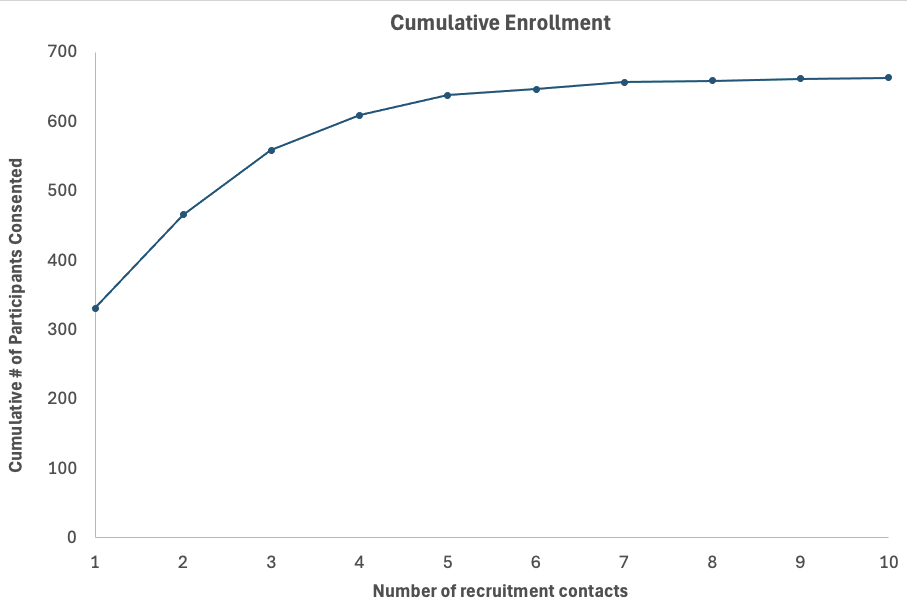

### Supplemental table 2: Enrollment rates by sociodemographic factors

Legend: Number of eligible infants approached and enrolled by various demographic factors. Data was abstracted from the medical record since survey data was not available for participants who did not enroll. Enrollment rates differed by site, and after stratifying by site, rates differed significantly by infant race and ethnicity and by family language. In the multivariable model, only race and ethnicity remained significantly associated with enrollment.

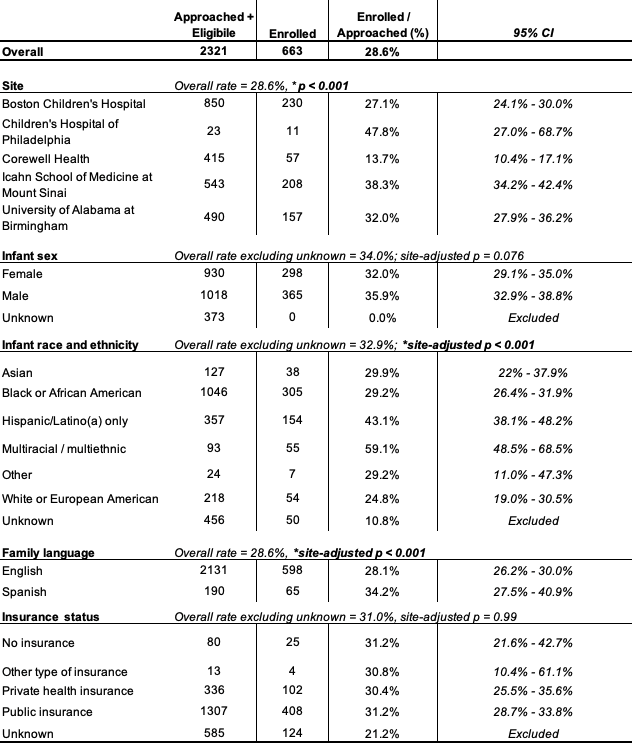

### Supplemental Table 3: Reasons for decline

Legend: Responses from parents who declined participation when asked, “Can you tell me the main reason you don’t want to participate?”

| **Reason for Decline**  **(Thematic buckets)** | **Representative quote(s)** | **Number reporting**  *(N = 539 families, 641 reasons reported)* |
| --- | --- | --- |
| I don't want my child / family to participate in research | "I don't want my son in any research."  “I am not interested in any research studies.”  “I don't want him to be in research.” | 208 |
| This project doesn't sound interesting/beneficial to me | "It doesn't sound beneficial...it just sounds like a study." | 137 |
| The study will take too much of my time / I'm too busy | "I don't feel as if I could follow through on a study at this time as I am overwhelmed with a new baby right now."  "It's a timing issue."  "Too much going on" | 95 |
| I don't want my child to give a study sample / have an extra heel stick or blood sample | "I don't want to add any unnecessary harm like a needle to my baby."  Baby was in NICU and did not want to have unnecessary tests or pokes on her baby.  Mom feels he is too young at this time and does not want blood test. | 60 |
| I don't want to have my child’s DNA extracted / my child to have genetic testing | Mom states she spoke with her husband and discussed the project and had friend with similar testing and they are not interested in genetic testing.  Mom says she is concerned about how genetic information is handled.  I don't want doctors / insurance companies / others to know genetic information about my child. | 41 |
| Other reason | Dad states he has no trust in government system.  Prior negative experience with another research study involvement: she was contacted too often with requests to complete surveys.  Both parents declined participation because it's their first born and they are being cautious.  Does not want study team to have access to child's records for 18 years, it doesn't sit well with us. | 19 |
| My family/child has already received genetic testing | Other child had genetic testing in the past and family does not want to participate.  Comfortable with the prenatal testing they had done. | 17 |
| I don't want my child's data to be shared | [Mom] would not want this data available to someone that she doesn't know where anyone could use it. | 13 |
| I don't want to learn results / wouldn't want to know about possible health risks | "I want to address the problems one at a time and don't get ahead of myself."  [Mom] declined participation because she felt anxious about learning something that could not be treated. | 12 |
| Family with twins (only one eligible due to randomized controlled trial design) | Parents have twins and did not want to pick just one baby. | 10 |
| This testing is unnecessary / my child is healthy | "My baby is already healthy, so he doesn't need this."  "I don't think it is necessary. I do not want to take that chance."  The rest of the children are fine, testing doesn't seem necessary. | 7 |
| Parents are not in agreement about participation | "Dad wouldn't be too happy with this kind of study"  Mom states she is interested but her partner is not interested at this time. | 6 |
| I am worried specifically about uncertain results | "It would make me worry too much"  Parents had already experienced a stressful situation with prenatal genetic testing. They did not want to learn further genetic information that could cause uncertainty and stress. | 5 |
| I definitely want my child to have genetic testing / I don't want to be in the control group | Not available | 4 |
| I am concerned about insurance discrimination | "Don't want this to hinder my daughter's ability to get life insurance."  Mom declined participation because she did not want this genetic information to impact him in the future if he moved and needed life or disability insurance. | 4 |
| Family not available due to move | "i am leaving [clinic] for my primary care." | 3 |
